# Intersubject Variability of Field Distributions in Transcranial Ultrasonic Neuromodulation

**DOI:** 10.64898/2026.12.21.26371114

**Authors:** Tom Plovie, Emmeric Tanghe, Thomas Tarnaud

## Abstract

**Objective:** The most studied mechanisms in ultrasound neuromodulation are the harmonic pressure and temperature. However, the acoustic radiation force, tissue displacement and strain are gaining importance. The latter mechanisms are still not well examined in computational studies in the human brain.

**Methods:** This study uses 49 CT head models to simulate harmonic pressure, radiation force, tissue displacement, and strain. Two transducers are simulated: one of Olympus and one of Brainbox, both placed on the C4 location and aimed at the motor cortex (M1). The harmonic pressure is simulated first. From this, the acoustic radiation force is calculated and used as input for the second viscoelastic simulation calculating the tissue displacement and strain. The variability of the characteristics of the field distributions are examined and correlated with skull metrics.

**Results:** The simulations give pressure fields in the order of 500 kPa, resulting in displacements in the order of 100 nm and a strain of 0.001 %. Weak to moderate correlations between field metrics and skull metrics were found. The Brainbox transducer shows a larger decrease in maximal field values and a larger increase in full width at half maximum compared to the free space simulation. The focal regions of the different physical mechanisms show partial overlap, however, the locations of the maxima of the different mechanisms are at different locations. Conclusion: This study examines intersubject variability of acoustic radiation force, tissue displacement, and strain for the first time in transcranial ultrasound. It shows the need for patient-specific treatment planning for all mechanisms, as well as the need for care because the focal spots of different mechanisms cover slightly different regions.

## I. Introduction

Transcranial focused ultrasound (TUS) is a non-invasive technique, capable of modulating both cortical and deeper brain regions [1], [2], [3]. However, the underlying mechanisms of TUS are not well understood. Because of this, the relative contributions of physical mechanisms, such as harmonic pressure, acoustic radiation force (ARF), and tissue displacement are unclear. Furthermore, the strong variability between human skulls (e.g., shape and thickness) can result in different field distributions between subjects. Differences in tissue heating for different configurations of tissues are shown in [4]. In [5], the pressure distribution obtained for 12 subjects is examined. No clear linear relationship is found between the pressure distribution and the skull thickness.

Whereas most studies only report on the harmonic pressure, ARF and tissue displacement are also expected to contribute to the mechanism of TUS. Some studies have investigated the ARF generated by the pressure field for ultrasound neuromodulation [6], [7]. Additionally, the tissue displacement caused by the ARF distribution is studied in [8], [6]. However, these papers are restricted to ARF and displacement in free space. Here, the influence of the interference pattern caused by two transducers on the ARF is studied in [6], [7]. It was found in [7] that an orthogonal positioning of both transducers causes the smallest focal spot. Ultrasound-induced displacement of the sciatic nerve and the brain is discussed in [9], [10]. Other literature on tissue displacement in the brain due to ultrasound is mainly found in elastography studies, where tissue displacement is used to estimate elastic properties of tissues [11], [12], [8]. In [13], recommendations are proposed on the ARF calculation method and the numerical hyperparameters for radiation force and viscoelastic displacement simulations in free space and for a simplified and a realistic skull model. The novelty of this paper is the simulation of the ARF and displacement fields for ultrasound neuromodulation, targeted through the skull. In this way, this is the first study that performs an *in silico* estimation of the order of magnitude of ARF in TUS over multiple skull models and characterizes intersubject variability of the ARF and displacement distributions. Subsequently, correlations are investigated between pressure, ARF, displacement and specific characteristics of the subject’s skull.

## II. Methods

### A. Head models

The head models were retrieved from CT scans from the cq500 database [14]. From this database, only healthy subjects were considered. Furthermore, only the models with a resolution smaller than 1 mm were kept. Models with insufficient slices were left out: all models had to contain everything above the ears. From the remaining models, 49 were selected for comparison of the pressure, ARF, and displacement fields. To transform the Hounsfield units to density (*ρ*), speed of sound (*c*) and attenuation (*α*), the following formulas from [15] were used:

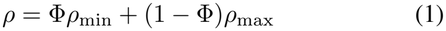

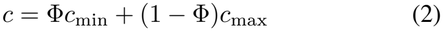

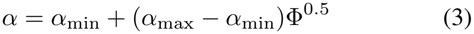

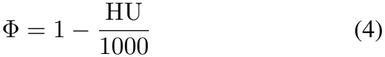

with *ρ*_min_ = 1000 kg*/*m^3^, *ρ*_max_ = 2100 kg*/*m^3^, *c*_min_ = 1500 m*/*s, *c*_max_ = 2900 m*/*s, 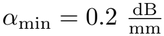, and 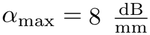. HU is the Hounsfield unit [15], [16], [17]. For the pressure simulations, only the skull tissue and brain tissue are considered. The media inside and outside the skull are assigned the properties of brain tissue (Table I).

**TABLE I:**
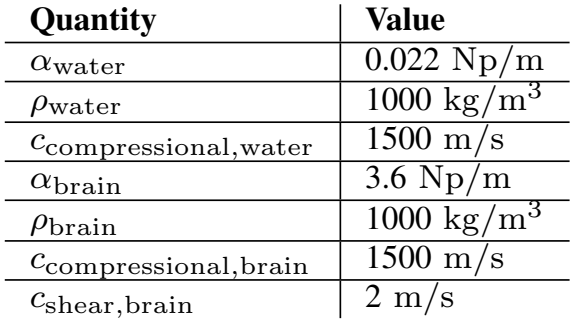
Medium parameters used for the pressure and displacement simulations.

| **Quantity** | **Value** |
|---|---|
| *α*<sub>water</sub> | 0.022 Np/m |
| *ρ*<sub>water</sub> | 1000 kg/m<sup>3</sup> |
| *c*<sub>compressional,water</sub> | 1500 m/s |
| *α*<sub>brain</sub> | 3.6 Np/m |
| *ρ*<sub>brain</sub> | 1000 kg/m<sup>3</sup> |
| *c*<sub>compressional,brain</sub> | 1500 m/s |
| *c*<sub>shear,brain</sub> | 2 m/s |

For the displacement simulation, a beam around the ARF is taken, for which the ARF is larger than 25 % of its maximum. A PML layer of 5 mm is used. Skull tissue is left out in order to reduce the computation time. The shear wave speed is set to 2 m*/*s and the shear wave attenuation is set equal to the compressional attenuation, since it was established that this parameter barely affects the final result [18], [19]. The medium parameters are summarized in Table I.

From the displacement result, the maximal principal strain is calculated. The elements of the strain tensor *ϵ*_*ij*_ are calculated by

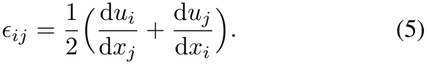

Here, *u*_*i*_ is the displacement in direction *i. x*_*j*_ is the *j*th coordinate. The maximal principal strain is then the highest eigenvalue of the strain tensor.

### B. Transducer placement

The transducer is placed on the C4 position, above the motor cortex. The transducer is then oriented so that the main axis of the transducer is orthogonal to the tangential plane of the skull. Finally, the transducer is shifted along the transducer’s main axis in order to place the transducer as close to the scalp as possible and to avoid overlap. Two transducers are chosen to target the M1 region. The first one is the Olympus V391-SU with an aperture of 29 mm and a radius of curvature of 38 mm [20], [21], [22]. The second one is the Brainbox NeuroFUS PRO DPX 500 [23], [24]. This transducer has an aperture of 64 mm, a radius of curvature of 63.2 mm and consists of 4 concentric, equiareal piezo elements that can be controlled individually. The amplitudes and phases are calculated through time reversal and chosen so that the transducer has a focal point at 38 mm in free space. A driving frequency of 500 kHz is used for both transducers.

### C. Pressure field, acoustic radiation force and displacement simulations

All simulations were run using the k-Wave toolbox in Matlab 2024b. The `kspaceFirstOrder3D` solver was used for the pressure simulations and the `pstdElastic3D` solver was used for the displacement simulations [25], [26]. Because of the linearity of these solvers, the results are valid for all applied transducer pressures through linear rescaling of pressure distributions and quadratic rescaling of the ARF and displacement fields. All simulations were run on the GPU clusters of the Supercomputer Infrastructure (STEVIN) at Ghent University.

When the medium parameters are set and the transducer is placed in the simulation domain, the first step is to simulate the pressure. This is done by setting a boundary condition on the transducer surface of 1 MPa. The simulation is run for 500 *µ*s with a Courant-Friedrichs-Lewy number (cfl) of 0.05. A grid spacing of 17 points per wavelength is used, which is needed for accurate modeling of the ARF as observed in [13]. Next, the ARF was calculated using the following formula [13]:

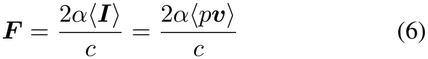

Here, *p*, ***v*** and ***I*** are the pressure, velocity and intensity, respectively. ⟨·⟩ refers to temporal averaging over one acoustic period. The ARF is then converted to a velocity source to be used as an input for the simulation of the displacement field in k-Wave as in [8]. In k-Wave, a force source is described by:

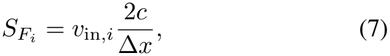

where *v*_in,*i*_ is the velocity source in direction *i* and Δ*x* is the length of one side of a voxel. Because the ARF is a body force, the velocity source is thus calculated by

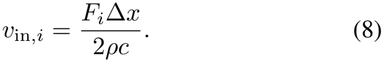

Finally, the elastic simulation is run to obtain the tissue displacement. For this simulation, a cfl of 0.3 and a spatial discretisation of 5 points per wavelength are used. A pulse duration of 5 ms and a simulation time of 10 ms are used. Since the grids are not the same for the pressure and the displacement simulation, the ARF is linearly interpolated to be used as an input for the latter. The voxel size of the displacement simulation is kept larger than the voxel size of the pressure simulation in order to minimize numerical errors from interpolation. Simulation domain cropping was used for the pressure simulations to limit the memory requirements.

To crop the simulation domain, a box is drawn around the transducer (i.e., width and height of the box are equal to the transducer aperture). In this way, the sides of the skull are cut off. The length of the box is such that the whole skull in the axial direction of the transducer is included (Figure 1). A perfectly matched layer (PML) of 10 mm is added at the borders of the simulation domain. For the displacement simulations, the domain is cropped further to limit computation time: a box is drawn around the region where the ARF is larger than 25 % of the maximal ARF.

**Fig. 1:**
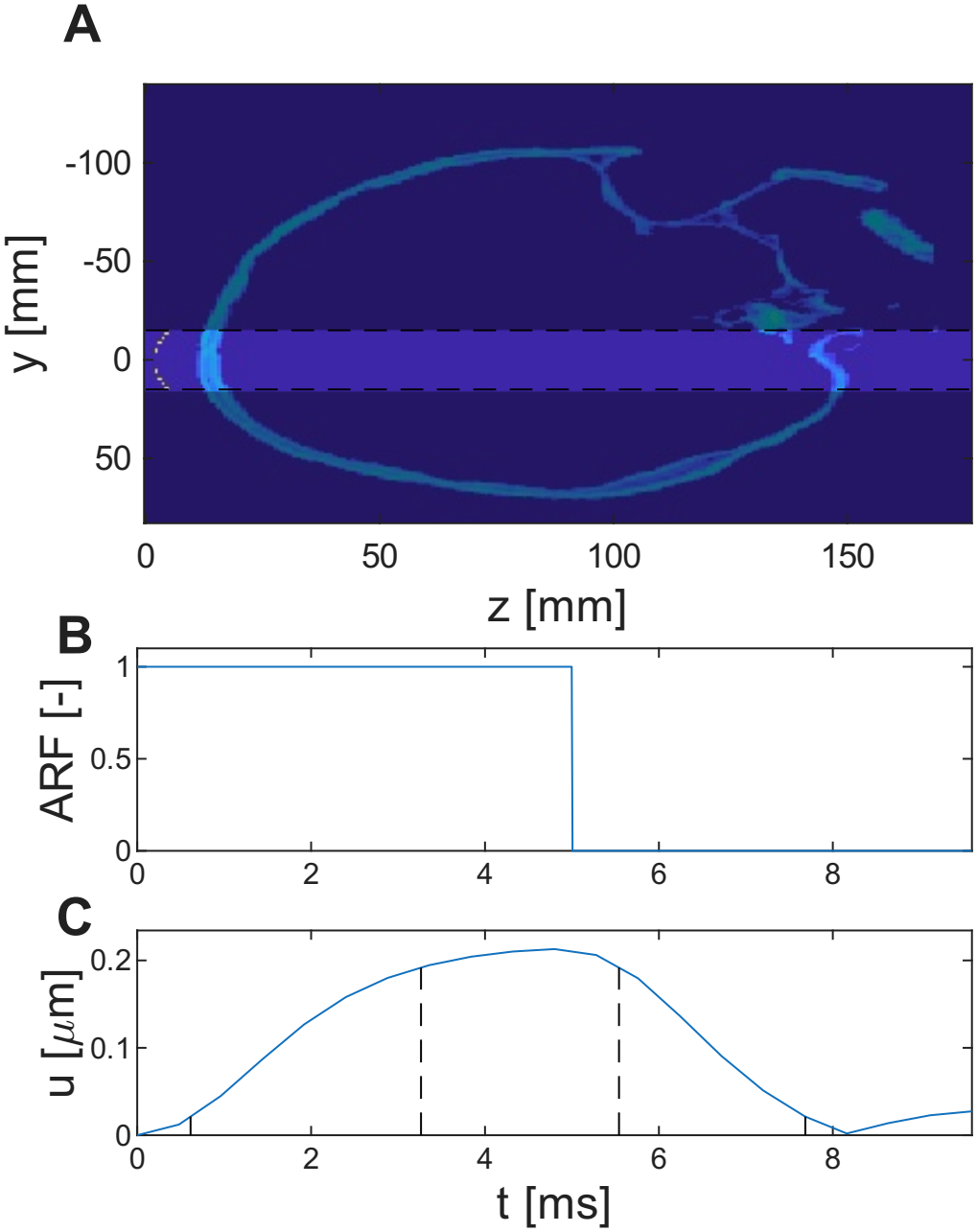
**A**: Cropping based on the transducer size, where the bright region between the dashed lines is the cropped volume used for the simulation. The transducer is indicated in yellow. **B**: Normalized ARF input used for the displacement simulations. **C**: Evolution of the displacement as a function of time, indicating the rise and fall time based on 10 % and 90 % of the maximal displacement.

### D. Derived metrics and analysis

In order to analyse the pressure, ARF, and displacement fields, the following metrics are defined. For each field, the maximum value and its spatial location relative to the transducer position were determined. Additionally, the 6 dB full width at half maximum (FWHM) was calculated by fitting an ellipsoid to the region where the field magnitude exceeded half of its maximum value. The three principal axes of the ellipsoid are reported as metrics for the resolution of the focal spot. The distance from the focal spot to the target (*d*_target_) is reported as well. The target is defined as the middle of the cortex, which is the point 5 mm below the skull [27], [28]. In case of the displacement, the previous metrics are analysed at multiple time points. Moreover, the rise and fall times are reported, defined as the times to increase or decrease the displacement between 10 % and 90 % of its maximal value.

Some metrics are defined for the skull to enable comparison between the different subjects. Because the biggest influence is coming from the part of the skull that is just below the transducer, the part of the skull within a cylinder defined by the exit plane of the transducer is taken for the analysis. From the part of the skull that is within this cylinder, the volume of skull tissue and the average skull thickness is retrieved. Furthermore, the mean, median and standard deviation of the density, speed of sound and attenuation for this part of the skull are calculated. The skull ratio is the ratio of the volumes of cortical and cancellous bone, where cortical bone is everything above 1200 kg*/*m^3^ and cancellous bone is everything below 1200 kg*/*m^3^ [29]. Next, two metrics are defined to get insight into the curvature of the skull. First, the widely used cranial index (CI) is calculated [30], [31]. This metric gives information on the whole skull and is defined as:

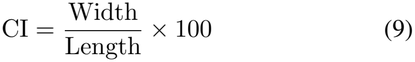

Second, the average distance from the exit plane of the transducer at the C4 location to the skull is determined: a larger average distance means a more curved skull.

## III. Results

### A. Free space simulation

A free space simulation is performed first as a reference to obtain more information on the transducer gain, focal distance, and beam width. In a clinical context, a free space calibration is usually the only information available about a transducer prior to application in humans. The distribution of pressure, ARF, and displacement is shown in Figure 2. The field characteristics are summarized in Table II. The maximal pressure and ARF are considerably larger for the Brainbox transducer compared to the Olympus transducer, with increases of 93.9 % and 234.2 %, respectively. In contrast, the maximal displacement is only 4.8 % higher for the Brainbox transducer. The focal distance is larger for the Brainbox transducer for all investigated fields. However, the distance between the maxima of the pressure and displacement fields is 4.35 mm for the Olympus transducer and only 1.1 mm for the Brainbox transducer. The axial and lateral FWHM of the pressure field are 24.25 mm and 2.00 mm larger, respectively, for the Olympus transducer. For the displacement field, the axial and lateral FWHM are 19.8 mm and 3.6 mm larger, respectively, for the Olympus transducer. The corresponding 6 dB volumes are also substantially larger for the Olympus transducer, namely 0.51 versus 0.050 cm^3^ for the pressure field, 0.15 versus 0.019 cm^3^ for the ARF field, and 0.85 versus 0.10 cm^3^ for the displacement field. It has to be noted that even though these simulations result in high pressures, because of the linearity of the used solvers, the results can be scaled linearly for the pressure and quadratically for the ARF and displacement.

**TABLE II:** Summary of the field metrics of the pressure, ARF, and displacement distribution in free space.

|  | Olympus | Brainbox |
|---|---|---|
| *P*<sub>max</sub> [MPa] | 6.52 | 12.64 |
| Focal distance (P) [mm] | 30.75 | 39 |
| 6 dB Volume (P) [cm<sup>3</sup>] | 0.51 | 0.050 |
| Axial FWHM (P) [mm] | 35.5 | 11.25 |
| Lateral FWHM (P) [mm] | 4.75 | 2.75 |
| ARF<sub>max</sub> [*μ*N/cm<sup>3</sup>] | 890.18 | 2975.4 |
| Focal distance (ARF) [mm] | 30.75 | 39 |
| 6 dB Volume (ARF) [cm<sup>3</sup>] | 0.15 | 0.019 |
| Axial FWHM (ARF) [mm] | 23.25 | 8.25 |
| Lateral FWHM (ARF) [mm] | 3.25 | 2 |
| u<sub>max</sub> [nm] | 796.49 | 834.59 |
| Focal distance (u) [mm] | 35.1 | 39.5 |
| 6 dB Volume (u) [cm<sup>3</sup>] | 0.85 | 0.10 |
| Axial FWHM (u) [mm] | 29.4 | 9.6 |
| Lateral FWHM (u) [mm] | 7.8 | 4.2 |

**Fig. 2:**
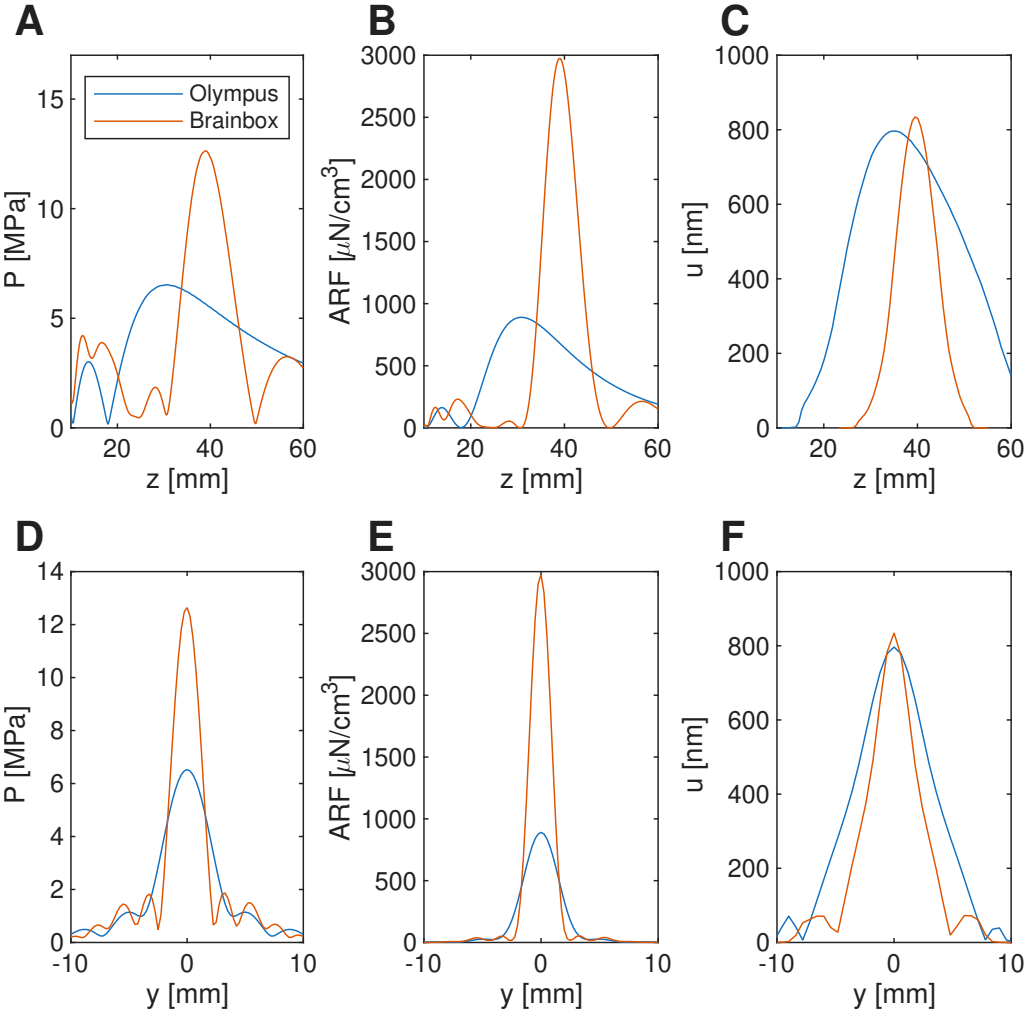
Free space simulations for the Olympus and Brainbox transducers. **A-C**: Pressure, ARF, and displacement (at the maximum after 5 ms) field on the main axis. **D-F**: Pressure, ARF, and displacement field on a lateral axis through the maximum.

### B. Intersubject variability of field metrics

First, the distribution of the different individual field metrics is investigated. The distributions of the metrics for pressure and ARF are shown in Figure 3. The results of the metrics of the displacement distributions are shown in Figure 4. The median values and interquartile ranges are summarized in Tables III–IV.

**TABLE III:** Summary of univariate results of the pressure and ARF distribution in identical correlation patterns.

|  | Median (Olympus) | Interquartile range (Olympus) | Median (Brainbox) | Interquartile range (Brainbox) |
|---|---|---|---|---|
| *P*<sub>max</sub> [MPa] | 0.62 | 0.25 | 0.48 | 0.22 |
| Focal distance (P) [mm] | 22.3 | 11.3 | 29.4 | 16.2 |
| 6 dB Volume (P) [cm<sup>3</sup>] | 1.88 | 1.20 | 1.73 | 1.82 |
| Axial FWHM (P) [mm] | 29.0 | 8.8 | 30.4 | 4.9 |
| Lateral FWHM (P) [mm] | 4.9 | 1.3 | 6.8 | 3.7 |
| Distance to target (P) [mm] | 6.0 | 7.7 | 9.5 | 9.5 |
| ARF<sub>max</sub> [*μ*N/cm<sup>3</sup>] | 108 | 91.2 | 66.3 | 55.8 |
| Focal distance (ARF) [mm] | 22.9 | 12.1 | 33.1 | 13.3 |
| 6 dB Vol-ume (ARF) [cm<sup>3</sup>] | 0.49 | 0.58 | 0.21 | 0.48 |
| Axial FWHM (ARF) [mm] | 18.9 | 11.4 | 19.5 | 15.1 |
| Lateral FWHM (ARF) [mm] | 3.3 | 0.9 | 4.0 | 2.8 |
| Distance to target (ARF) [mm] | 6.0 | 8.1 | 14.2 | 17.2 |

**TABLE IV:** Summary of univariate results of the displacement distribution.

|  | Median (Olympus) | Interquartile range (Olympus) | Median (Brainbox) | Interquartile range (Brainbox) |
|---|---|---|---|---|
| *u*<sub>1ms</sub> [nm] | 65.9 | 59.6 | 22.5 | 33.0 |
| *u*<sub>max</sub> [nm] | 189.3 | 156.3 | 107.9 | 79.4 |
| Focal distance (after 1 ms) [mm] | 30.8 | 13.4 | 38.3 | 12.9 |
| Focal distance (at maximum) [mm] | 34.7 | 5.2 | 42.3 | 7.4 |
| 6 dB Volume (after 1 ms) [cm<sup>3</sup>] | 0.82 | 0.56 | 0.66 | 0.70 |
| 6 dB Volume (at maximum) [cm<sup>3</sup>] | 2.58 | 1.01 | 4.95 | 4.61 |
| Axial FWHM (after 1 ms) [mm] | 21.9 | 6.1 | 21.0 | 11.2 |
| Axial FWHM (at maximum) [mm] | 23.1 | 5.6 | 24.8 | 6.1 |
| Lateral FWHM (after 1 ms) [mm] | 3.6 | 0.83 | 4.2 | 2.4 |
| Lateral FWHM (at maximum) [mm] | 5.4 | 0.6 | 7.9 | 3.6 |
| Distance to target [mm] (at maximum) | 10.7 | 7.2 | 16.2 | 8.6 |
| t<sub>rise</sub> [ms] | 2.8 | 0.33 | 3.6 | 0.66 |
| t<sub>fall</sub> [ms] | 2.3 | 0.29 | 2.6 | 1.1 |
| t<sub>max</sub> [ms] | 4.8 | 0.18 | 5.4 | 0.83 |
| *ϵ*<sub>max</sub> [%] | 0.0019 | 0.0017 | 0.0010 | 0.0008 |
| 6 dB Volume (strain) [cm<sup>3</sup>] (at maximum) | 4.97 | 4.02 | 7.24 | 5.04 |

**Fig. 3:**
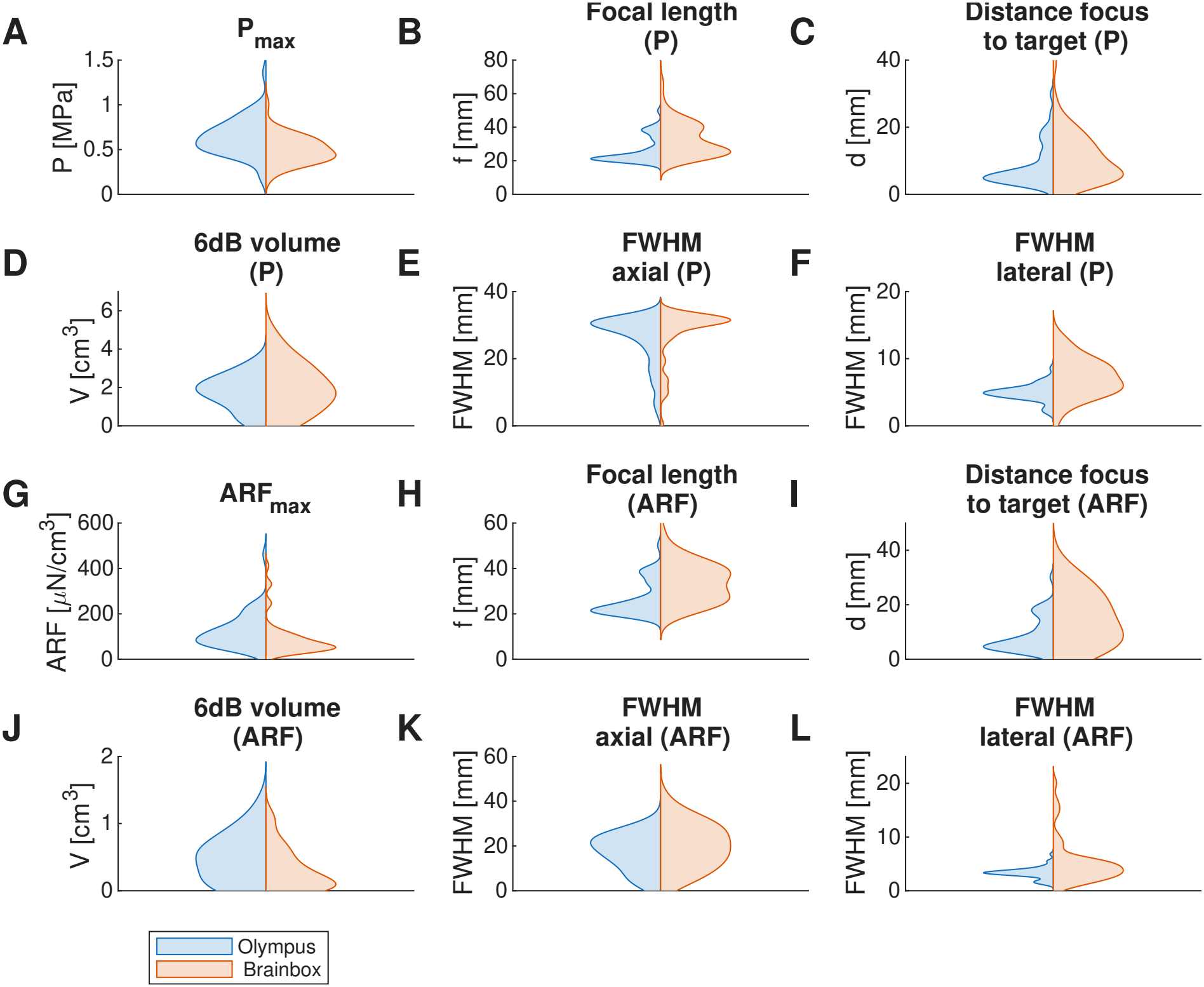
Violin plots showing large variances for all metrics. **A**: maximal pressure, **B**: focal distance of pressure distribution, **C**: distance from focal spot to target of pressure distribution, **D**: volume of the focal spot of the pressure distribution, **E**: main axis of focal spot of pressure distribution, **F**: lateral axis of focal spot of pressure distribution, **G-L**: Same quantities as A-F for the ARF.

**Fig. 4:**
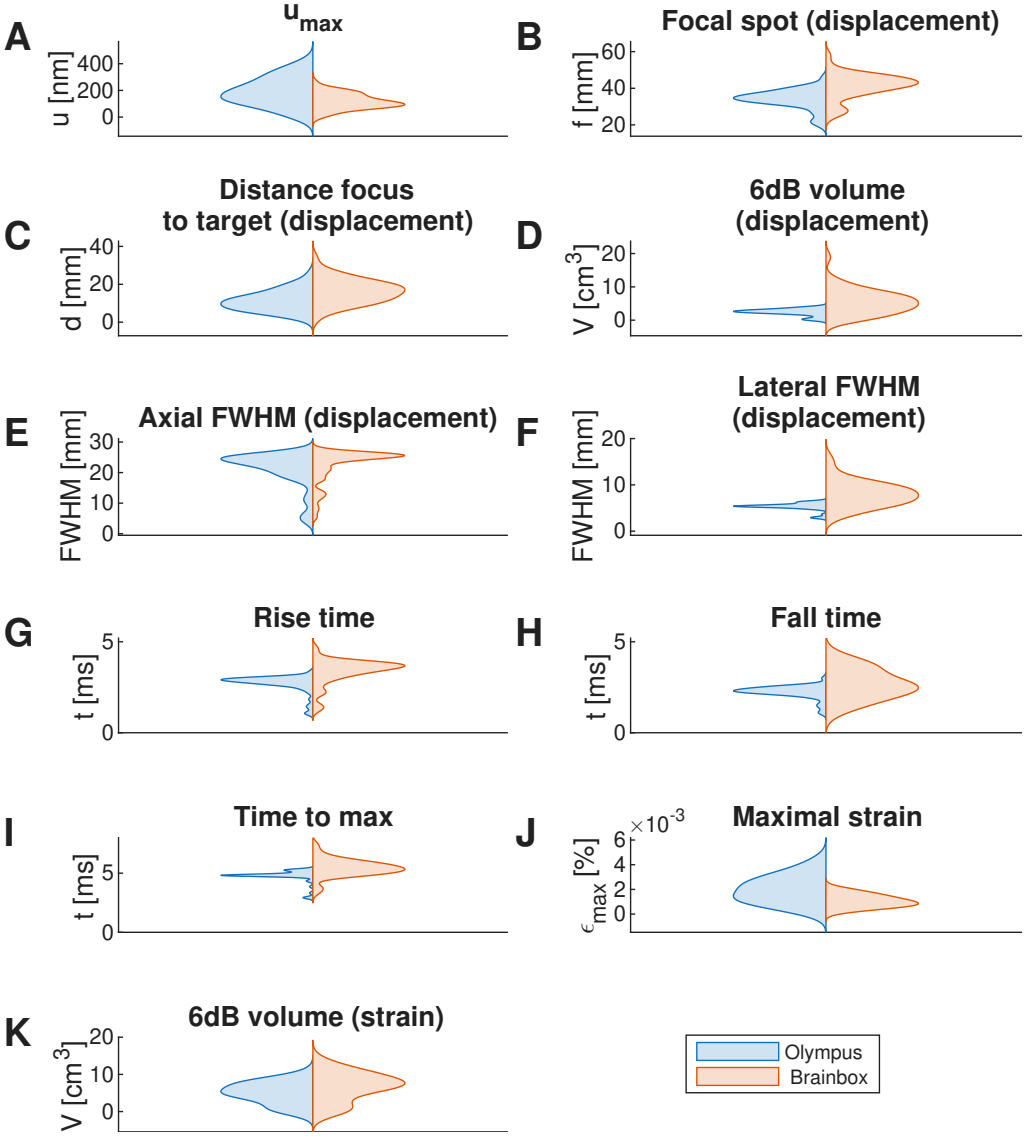
Violin plots of **A**: maximal displacement, **B**: focal distance of displacement distribution, **C**: distance to target of displacement distribution, **D**: volume of the focal spot of the displacement distribution, **E**: axial FWHM of displacement, **F**: lateral FWHM of displacement, **G**: rise time of displacement, **H**: fall time of displacement, **I**: time to reach maximal displacement, **J**: maximal strain, and **K**: volume of the focal spot of the strain distribution.

There is a decrease in median peak pressure of 90.5 % compared to free space for the Olympus transducer and 96.2 % for the Brainbox transducer. The median peak ARF decreases 87.9 % and 97.8 %, respectively. The peak values of both fields were higher for the Brainbox transducer compared to the Olympus transducer in free space, whereas the reverse holds for insonication through skull tissue. The maximal displacement decreases 76.2 % and 87.1 % w.r.t. free space for the Olympus and Brainbox transducer, respectively.

The axial and lateral FWHM are similar for both transducers, whereas both axial and lateral FWHM was smaller for the Brainbox transducer in free space. Lastly, the variability of the focal distance of the pressure is similar for both transducers: the ratio of the median and the interquartile (IQ) range is 1.97 for Olympus and 1.81 for Brainbox.

The tissue displacement focal distance increases with time (±4 mm for both transducers from *t* = 1 ms until *t* = 5 ms) and is ±12 mm larger for the displacement field compared to the pressure and ARF fields for both transducers at *t* = 5 ms. The FWHM of the displacement distribution increases with time in both the axial and lateral directions. Higher rise time, fall time and time to reach maximal displacement, as well as a higher variability for all three time metrics, are observed for the Brainbox transducer. In particular the IQ range of the fall time is 1.1 ms for the Brainbox transducer and 0.29 ms for the Olympus transducer and the IQ range of the time to maximal displacement is 0.83 ms for the Brainbox transducer and 0.18 ms for the Olympus transducer.

The maximal strain is twice as high for the Olympus transducer with an IQ range of 0.0017 % compared to 0.0008 % for the Brainbox transducer.

Second, the relations between the different field metrics are investigated. In Figure 5, the relations between the respective metrics of pressure, ARF and displacement are shown. Figure 5A shows an increasing trend of the ARF with increasing pressure, except for a couple of outliers that do not follow the trend. Quadratic regression is used because in the plane wave approximation *v* ∝ *p*, and consequently ARF ∝ ⟨*p*⟩^2^. The *R*^2^ is calculated for the relation between ARF and *p*^2^.

**Fig. 5:**
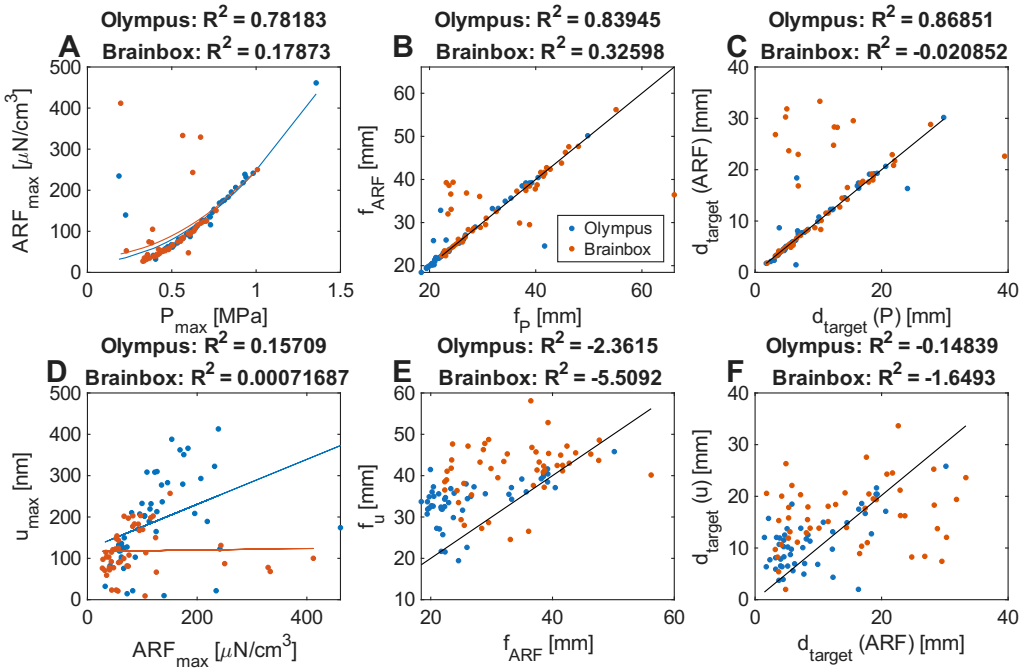
**A-C**: Relations between the ARF fields and pressure fields for both transducers, showing a better fit for the Olympus transducer than for the Brainbox transducer for the maxima of the fields (**A**), focal distances (**B**), and distances to the target (**C**). **D-F**: Relations between the displacement fields and ARF fields. Quadratic regression is used for **A** and linear regression for **D.** The other plots look at the goodness of fit of the first bisector.

Interestingly, the focal distance and the distance to the target are not the same for the ARF and pressure distribution for all subjects. There are 4 and 12 subjects for which the focal distances of the ARF and pressure fields differ with more than 5 % for the Olympus and Brainbox transducers, respectively. The reason for this is that the ARF is not only determined by the pressure, but also by the velocity distribution. Moreover, at shorter focal lengths and due to skull reflections, the linear plane wave relation (*p* = *ρcv*) does not necessarily hold. However, it was found that for the cases with a different focal distance for the ARF compared to the pressure distribution, a local maximum of the pressure could be found at that point. Overall, better *R*^2^ values are found for the relations between ARF and pressure for the Olympus transducer.

The observation that the focal spot does not necessarily coincide between different field distributions, is even more prominent when looking at the difference in focal distance and distance to the target between ARF and displacement. Here, no clear trend can be seen at all: 34 and 29 of all models have a difference in ARF and displacement focal distance of more than 10 % for the Olympus transducer and for the Brainbox transducer, respectively. For the relation between maximal displacement and ARF (Figure 5D), there seems to be a trend of increasing maximal displacement with increasing maximal ARF, but again not all subjects follow this trend and there are several outliers.

### C. Relation between field metrics and skull metrics

Spearman’s correlation coefficients between the field metrics and skull metrics are shown in Figures 6 and 7. The maximal absolute value of the Spearman correlation coefficient is 0.48 and 0.47 for the pressure field, 0.53 and 0.49 for the ARF field, and 0.63 and 0.61 for the displacement field, for the Olympus and Brainbox transducer, respectively. For the correlation between the metrics of the displacement field and the ARF field, the maximal absolute values are 0.86 and 0.88, for the Olympus and Brainbox transducer, respectively. Interestingly, although the correlations are low to moderate, almost all correlations between maximal field values and skull metrics are significant.

**Fig. 6:**
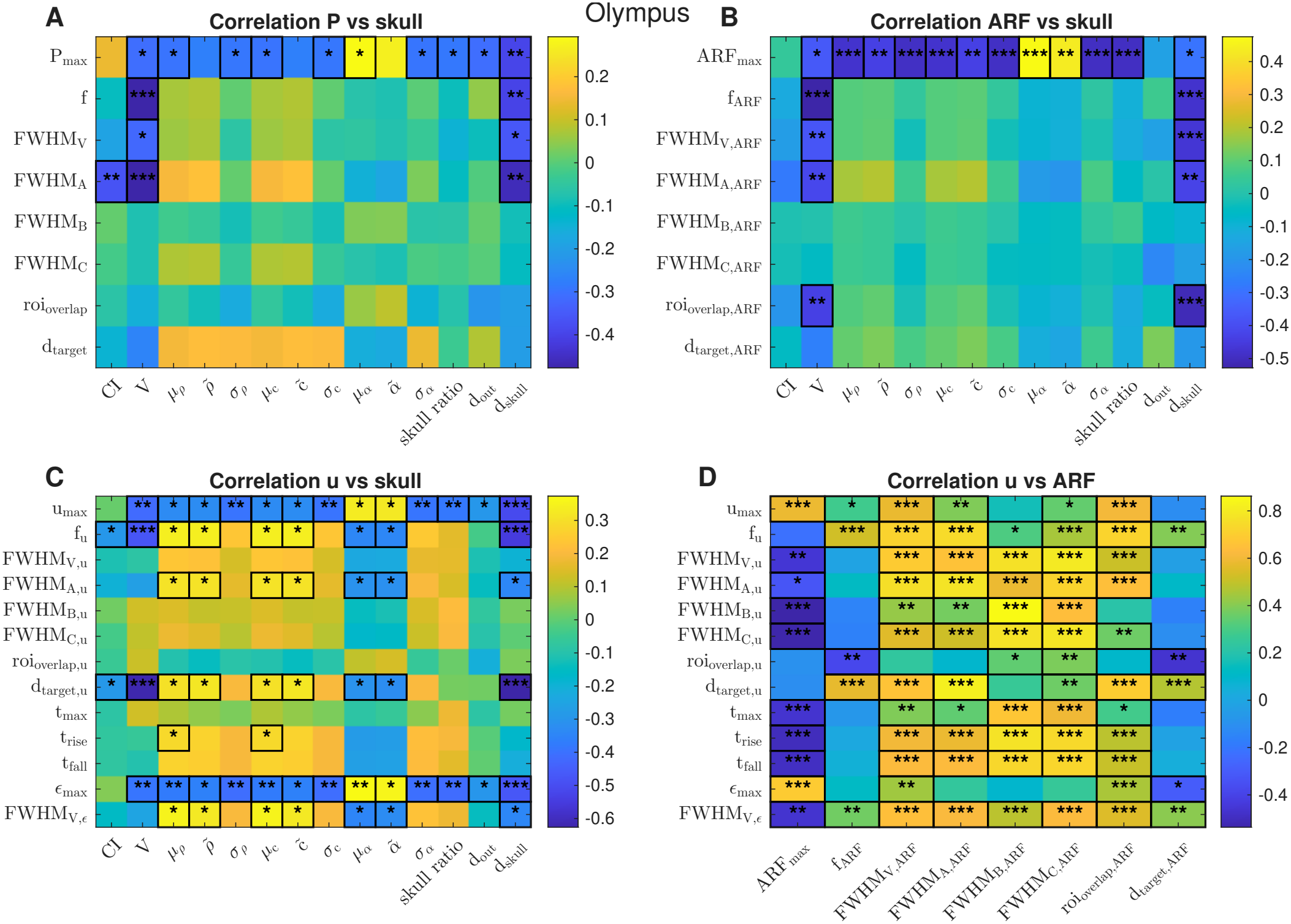
Spearman’s correlation for the Olympus transducer of **A**: pressure metrics versus skull metrics, **B**: ARF metrics versus skull metrics, **C**: displacement metrics versus skull metrics, and **D**: displacement metrics versus ARF metrics showing weak to moderate correlation for most and high correlation for some of the metrics. FWHM_V_ is the 6 dB volume, FWHM_A_ is the major axis of the focal spot, FWHM_B_ is the first minor axis of the focal spot, FWHM_C_ is the second minor axis of the focal spot. roi_overlap_ is the overlap of the focal spot with a sphere of 5 mm around the target location. skull_ratio_ is the volume ratio of cortical and cancellous bone, *d*_out_ is the average distance from the plane of the transducer to the skull, *d*_skull_ is the average skull thickness. V is the volume of the skull below the transducer. 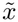 indicates the median of *x*. The statistical significant combinations are indicated. *: *p <* 0.05. **: *p <* 0.01. ***: *p <* 0.001.

**Fig. 7:**
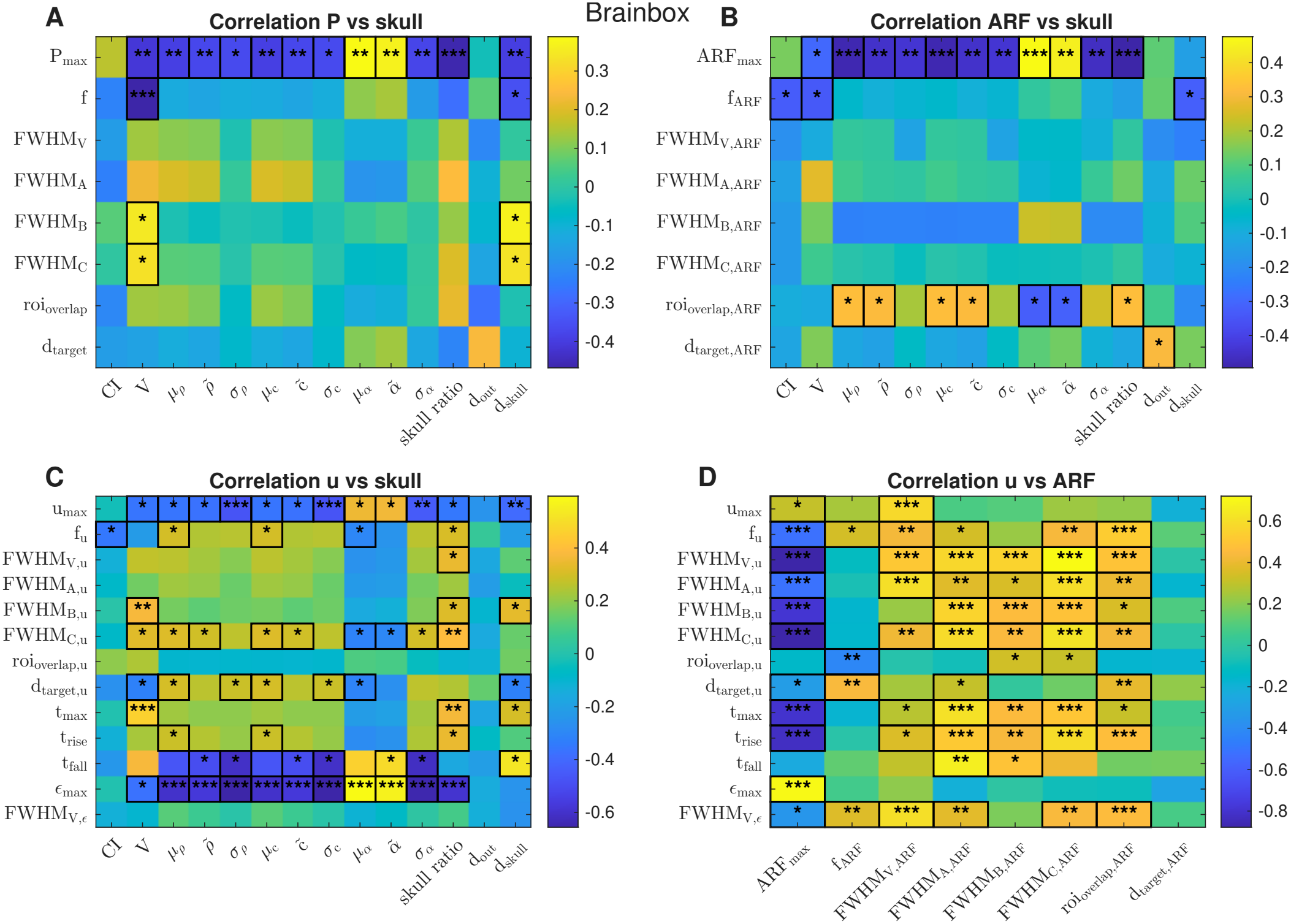
Spearman’s correlation for the Brainbox transducer of **A**: pressure metrics versus skull metrics, **B**: ARF metrics versus skull metrics, **C**: displacement metrics versus skull metrics, and **D**: displacement metrics versus ARF metrics showing weak to moderate correlation for most and high correlation for some of the metrics. The metrics are the same as in Figure 6. The statistical significant combinations are indicated. *: *p <* 0.05. **: *p <* 0.01. ***: *p <* 0.001.

The strongest Spearman’s correlation is observed between the volume of the focal spot of the displacement and the maximal ARF for the Brainbox transducer. There are only four combinations that lead to a correlation higher than 0.8 for the Olympus transducer and three for the Brainbox transducer. The exact significances of all correlations are given in the supplementary information. The identical correlation coefficients observed for density and speed of sound in Figure 6 and 7 arise from the CT-to-medium parameter mapping used in this study (((1) and (2)) only differ by a scaling factor and intercept). Consequently, variations in density and speed of sound are intrinsically linked, resulting

Furthermore, the maximum pressure, acoustic radiation force (ARF), and displacement exhibit a direct relationship with the mean skull attenuation. This behavior can be explained by the CT-to-medium parameter mapping defined in (1) and (3), where attenuation is inversely proportional to the HU, in contrast to density and speed of sound, which are directly proportional. As a result, higher attenuation values are associated with lower acoustic impedance of the skull, resulting in higher pressure, ARF, and displacement.

## IV. Discussion

First of all it was seen that there is a strong variation of the pressure field when the same transducer is placed on a different skull. This observation is similar to the findings in [5]. Moreover, the same conclusion can be drawn for the ARF and displacement fields. Building on this conclusion, this study investigates if there are simple relations that can be found between the ultrasound fields and skull measures. It was found that, although there are some trends, in general the correlation between individual skull and field metrics is weak to moderate.

Compared to free space, the maximal fields and spatial resolution of the focal spot decrease less for the Olympus transducer, which is a single element focused transducer, than for the Brainbox transducer, which is a focused array consisting of four elements. This may be because the Brainbox transducer was specifically optimized in this study with the time reversal method to achieve a specific focal length in free space, and not in a heterogeneous environment. Moreover, because the Brainbox transducer has a bigger aperture and has more oblique angles of incidence, there could be more scattering causing a larger difference with respect to free space. On the other hand, for the Brainbox transducer, the phases and amplitudes of the individual elements can be adjusted to increase performance per subject.

Depending on the subject, we observed different locations of the focal spot of the pressure and ARF distributions. This result is even more prominent for the focal location of the displacement and strain distributions, although there is still overlap of the focal spot (Figure 8). This result is interesting, because the underlying mechanism of ultrasound neuromodulation is not yet known. Multiple possible biophysical mechanisms are suggested, e.g., intramembrane cavitation and mechanosensitive ion channels [32], [33], [34]. These biophysical mechanisms can be driven through various physical pathways (e.g., harmonic pressure, radiation force, displacement and strain) [35]. As a result, the different focal spot locations of the different fields can result in unexpected neuromodulation zones. For example when only the harmonic pressure is simulated and used for neuronavigation, it is possible that neuronal activity is modulated in an unexpected zone caused by ARF and tissue displacement. Alternatively, when ultrasonic neuromodulation is guided by ARF-imaging techniques such as MR-ARFI (magnetic resonance acoustic radiation force imaging) and ultrasound displacement imaging [36], [9], [37], it is possible that neuronal activity is modulated in an unexpected zone caused by harmonic pressure.

**Fig. 8:**
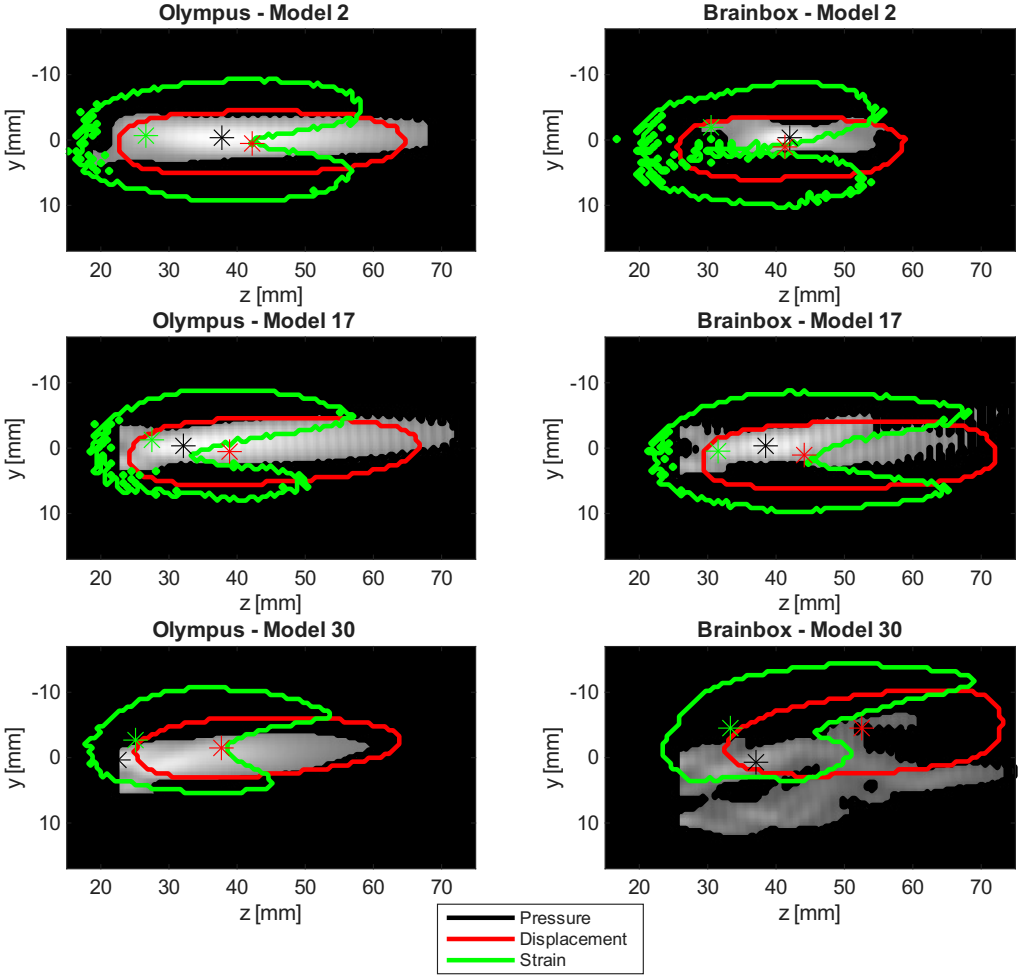
Examples of the focal spots for different mechanisms where the focal spot of the pressure is given in grayscale. The maxima are indicated with an asterisk. For consistency, the focal spots are the regions where the field is higher than half of the maximum of the respective fields. It shows a partial overlap between the different focal spots, with the biggest disjoint focal spot for the strain.

This study was performed for an often used target location on the skull (M1) and two transducers (Brainbox NeuroFUS Pro and Olympus) [38], [39], [20], [23]. Similar research for the pressure distribution was done by [5] for different transducers and different skull locations. In this study, no clear relations were found between maximal pressure and skull thickness. It is thus doubtful that investigating other skull locations or other transducers will give a more clear trend for the ARF and displacement fields. However, a possible next step, is to investigate whether multiple features of the ARF can be combined to give an accurate estimation of the displacement field metrics, without having to run the viscoelastic simulation.

## V. Conclusion

In conclusion, the simulations show that pressure fields in the order of several hundreds of kPa result in tissue displacements below one micrometer. However, no straightforward relation could be identified between skull metrics and the resulting pressure, ARF, or displacement fields. In addition, the focal locations of the pressure, ARF, and displacement fields do not necessarily coincide, which complicates treatment planning. Nevertheless, cases with shifted ARF focal spots still tend to exhibit high pressure amplitudes within the same region. The results also show a strong subject-dependent variability. This emphasizes the need for patient-specific treatment planning to accurately reach the intended target. Both transducers show similar amounts of variability between subjects. The focal distances of both transducers show differences as expected from the free space simulations.

Treatment planning is particularly valuable given the observed inter-subject differences of several centimeters in focal position, making axial steering essential for accurate targeting. For the Brainbox transducer, this can be resolved by choosing different relative phases and amplitudes on the piezo elements. For the Olympus transducer, this can be achieved by leaving more space between the scalp and the transducer. Finally, further investigation into the relative importance of the involved biophysical mechanisms is required to better understand the significance of the pressure, ARF, and displacement fields. Experimental validation remains necessary to assess the accuracy of the computational predictions. Given the large variability between subjects, such validation is necessary to determine how reliably simulations can predict the acoustic fields in practice.

## Data Availability

The code used in this paper is available on
https://github.com/toplovie/tFUSIntersubjectVariability.
The data of the field simulations are available on
10.5281/zenodo.24319159.

https://zenodo.org/records/24319159

## VI. Data Availability

The code used in this paper is available on https://github.com/toplovie/tFUSIntersubjectVariability.

The data of the field simulations are available on 10.5281/zenodo.24319159.

