## Supplementary text for "Intersubject Variability of Field Distributions in Transcranial Ultrasonic Neuromodulation"

### Supplementary Information: Intersubject Variability of Field Distributions in Transcranial Ultrasonic Neuromodulation


#### 1 Simulation time estimation

The simulation time needed to reach steady state in the head models is estimated based on a 1D model (Figure 1) that includes attenuation losses in the brain and transmission losses at the brain-skull interfaces. The relative pressure after $n$ reflections and propagating $n+1$ times through the brain is given by:

$$\frac{P_n}{P_0} = |r^n| \exp(-(n+1)\alpha L), \tag{1}$$

where $P_0$ is the initial pressure before attenuation, $r$ is the reflection coefficient given by

$$r = \frac{Z_{\text{skull}} - Z_{\text{brain}}}{Z_{\text{skull}} + Z_{\text{brain}}}, \tag{2}$$

with $Z = \rho c$ the impedance of the medium, where $\rho_{\text{brain}} = 1000\ \frac{\text{kg}}{\text{m}^3}$, $\rho_{\text{skull}} = 1700\ \frac{\text{kg}}{\text{m}^3}$, $c_{\text{brain}} = 1500\ \frac{\text{m}}{\text{s}}$, and $c_{\text{skull}} = 2300\ \frac{\text{m}}{\text{s}}$. $\alpha = 3.6\ \frac{\text{Np}}{\text{m}}$ is the attenuation in the brain, and $L$ is the characteristic length of the brain cavity. In Figure 1(right), the error is calculated based on (1) after reflection and propagation through the medium. This causes a sudden drop in the required simulation time to obtain an error smaller than 1 %, if the length of the cavity $L$ is increased such that the increase in ultrasonic atenuation $\exp(-(n+1)\alpha L)$ results in one fewer required reflection.

#### 2 Effect of cropping on the pressure and ARF distribution

As shown in [1], for heterogeneous media, a resolution of 17 ppw is advised to stay within 10 % numerical error on the FWHM, peak value and location w.r.t. the transducer of the ARF distribution. Because the simulation domain of a full head model is rather large, it is not possible to simulate such high grid resolutions within the computational capabilities of the infrastructure. For this

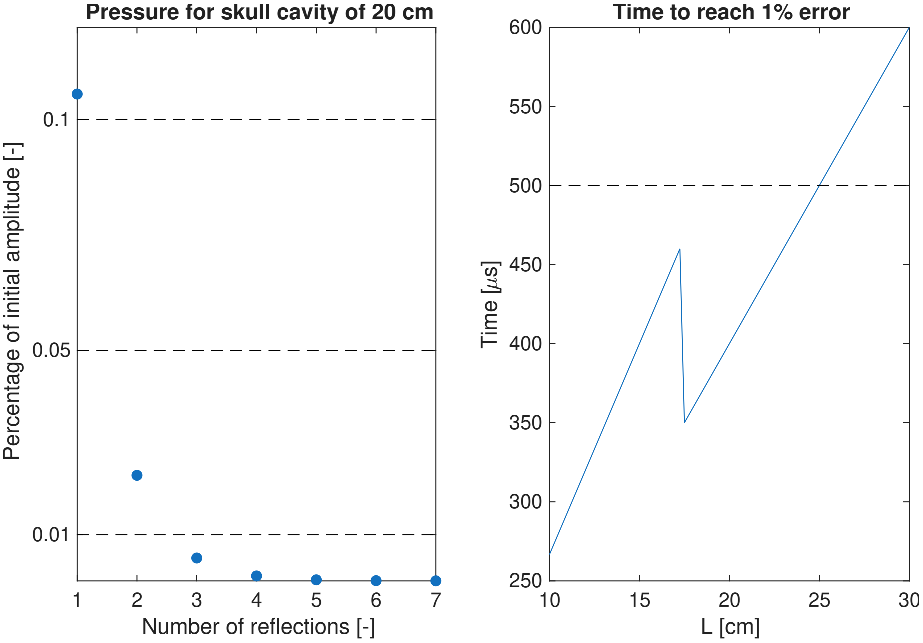


Figure 1: 1D model used for the estimation of the needed simulation time.

reason, the domain is cropped to the region along the direction of the transducer. However, in this case the sides of the skull are cut out and have thus no influence on the field anymore, as they would in reality. Instead, the skull is open and the ultrasound waves leave the simulation domain via the perfectly matched layer (PML). In this section it is checked whether cropping the simulation domain is justified in order to have a grid resolution of 17 ppw. The fields are shown in Figure 2. Visually, it can be seen that both the pressure and ARF fields show a similar pattern. Furthermore, the most important metrics of the fields are shown in Table 1. Here, it can be seen that the differences between using the full model and the cropped model is small: 2.6 % for the maximal pressure and 10 % for the focal distance. The difference when using the cropped model but with a grid resolution of 17 ppw instead of 8 ppw is 0.7 % for the maximal pressure and 2.4 % for the focal distance. This shows that using the cropped model is justified when using a higher grid resolution.

#### 2.1 Skull metrics

Figure 3 shows the distributions of the skull metrics of the 49 head models that are used. It can be observed that there are some small differences between both transducers while the same head models are used. This is because the skull metrics are calculated based on the part of the skull that is right underneath the transducer. The biggest difference is found for the skull volume and the distance

Table 1: Summary of the effect of cropping on the field distributions for the pressure and ARF

| | Full model (8 ppw) | Cropped model (8 ppw) | Cropped model (17 ppw) |
|---|---|---|---|
| $P_{max}$ [MPa] | 0.705 | 0.687 | 0.682 |
| Focal distance (P) [mm] | 34.5 | 38.3 | 37.4 |
| 3 dB volume (P) [$cm^3$] | 0.38 | 0.39 | 0.46 |
| 6 dB volume (P) [$cm^3$] | 1.46 | 1.47 | 1.63 |
| FWHM major axis (P) [mm] | 29.7 | 29.5 | 30.7 |
| FWHM minor axis (P) [mm] | 4.0 | 4.0 | 4.1 |
| $ARF_{max}$ [$\mu N/cm^3$] | 132.2 | 129.6 | 126.6 |
| Focal distance (ARF) [mm] | 39.8 | 39 | 38.5 |
| 3 dB volume (ARF) [$cm^3$] | 0.14 | 0.13 | 0.15 |
| 6 dB volume (ARF) [$cm^3$] | 0.42 | 0.40 | 0.47 |
| FWHM major axis (ARF) [mm] | 18.0 | 17.7 | 19.4 |
| FWHM minor axis (ARF) [mm] | 2.6 | 2.6 | 2.6 |

to the skull. The bigger aperture of the Brainbox transducer results in a larger included skull volume. Furthermore, the greater radius of curvature results in a larger average distance to the skull. This does not have a big influence on the average skull thickness that is 7.5 mm for the Olympus transducer and 7.8 mm for the Brainbox transducer. The thickest skull is 11.1 mm, and the thinnest skull is 5.3 mm. On average, the mean density of the part of the skull under the transducer is 1491.4 $kg/m^3$ and 1495.8 $kg/m^3$ for the Olympus and Brainbox transducers, respectively. The speed of sound is 2125.4 m/s and 2131 m/s for the Olympus and Brainbox transducers, respectively. The density and the speed of sound have an influence on the acoustic impedance and can cause differences in the reflection coefficient at the skull surface. The attenuation coefficient in the skull is on average 121.78 Np/m and 121.26 Np/m for both transducers.

### 3 Significance of correlations

The significances of the Spearman's correlations are shown in Figures 4 and 5.

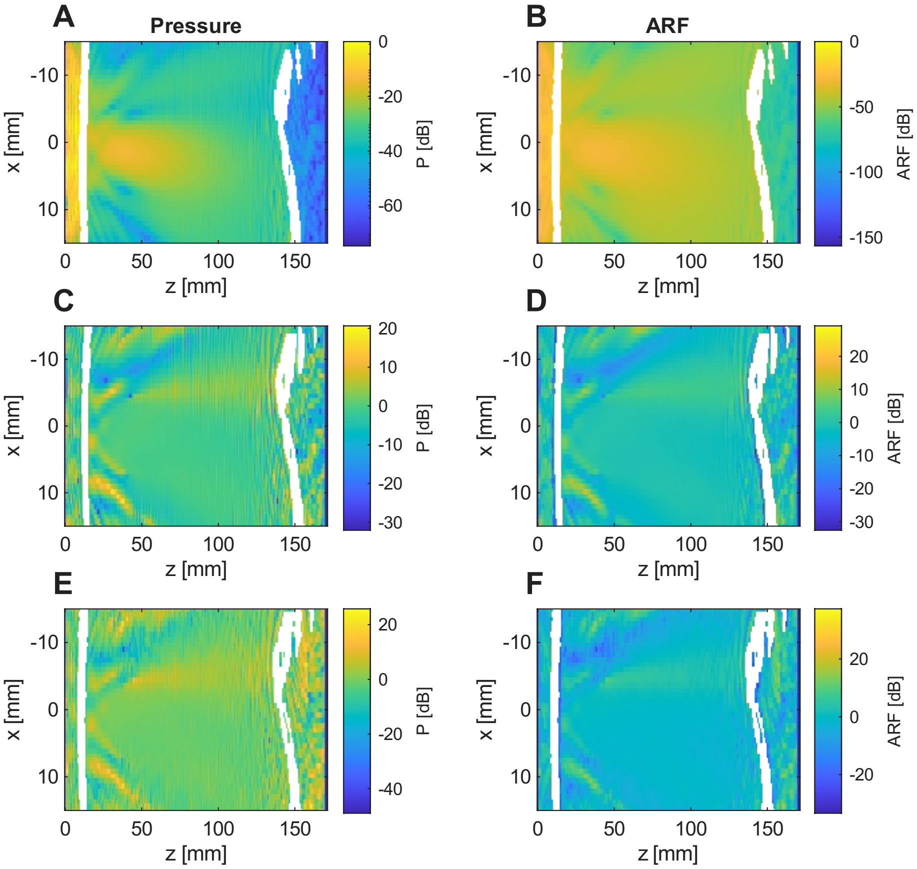


Figure 2: Effect of cropping for the Olympus transducer showing similar patterns for both pressure and ARF for cropped and non-cropped simulations. **A-B**: Pressure and ARF for the cropped model, simulated with 17 ppw resolution. **C-D**: Difference of pressure and ARF for the cropped model with 8 ppw resolution and 17 ppw resolution. **E-F**: Difference of pressure and ARF for the full model with 8 ppw resolution and cropped model with 17 ppw resolution.

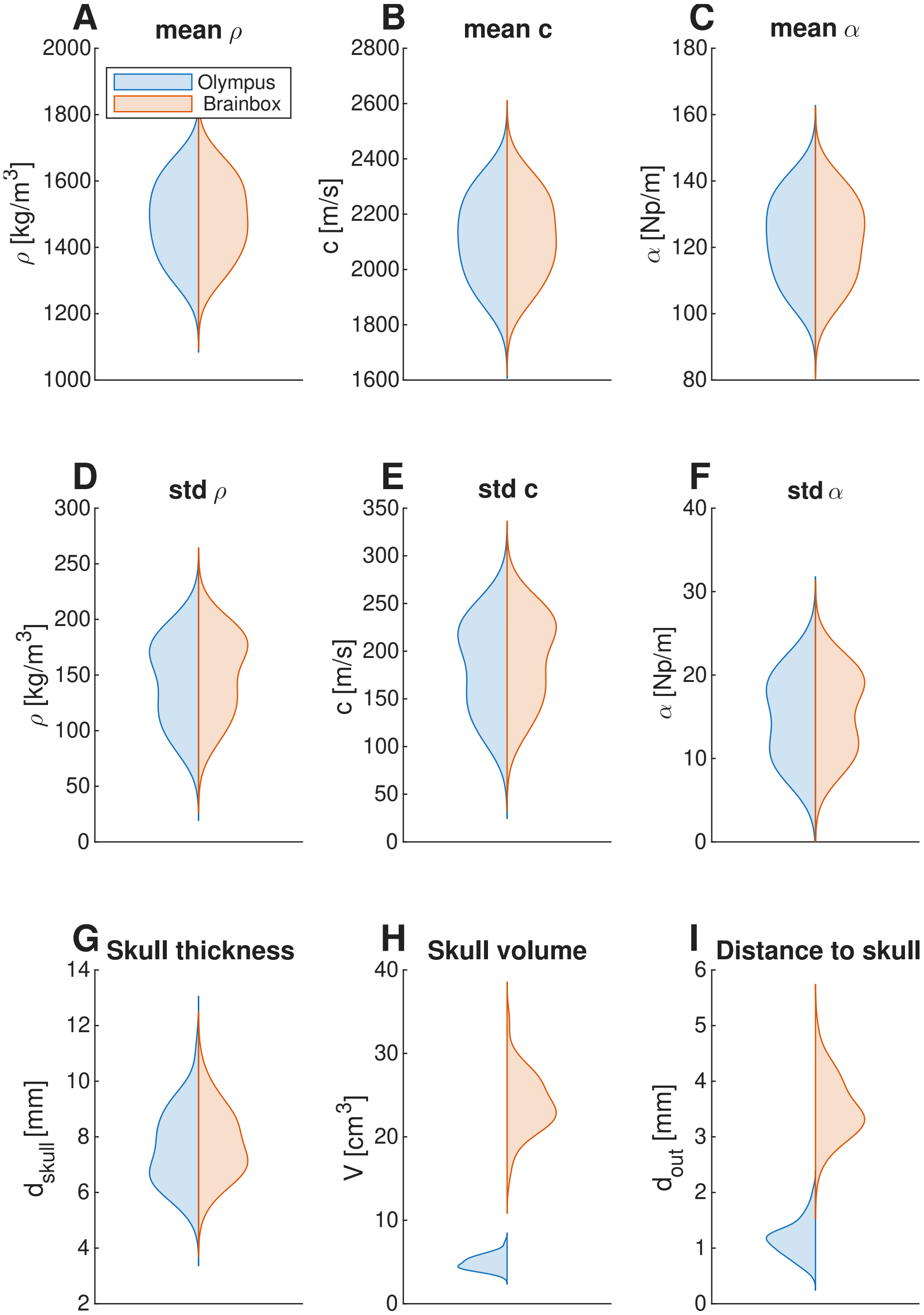


Figure 3: Violin plots of the most important skull metrics across all skulls for both transducers.

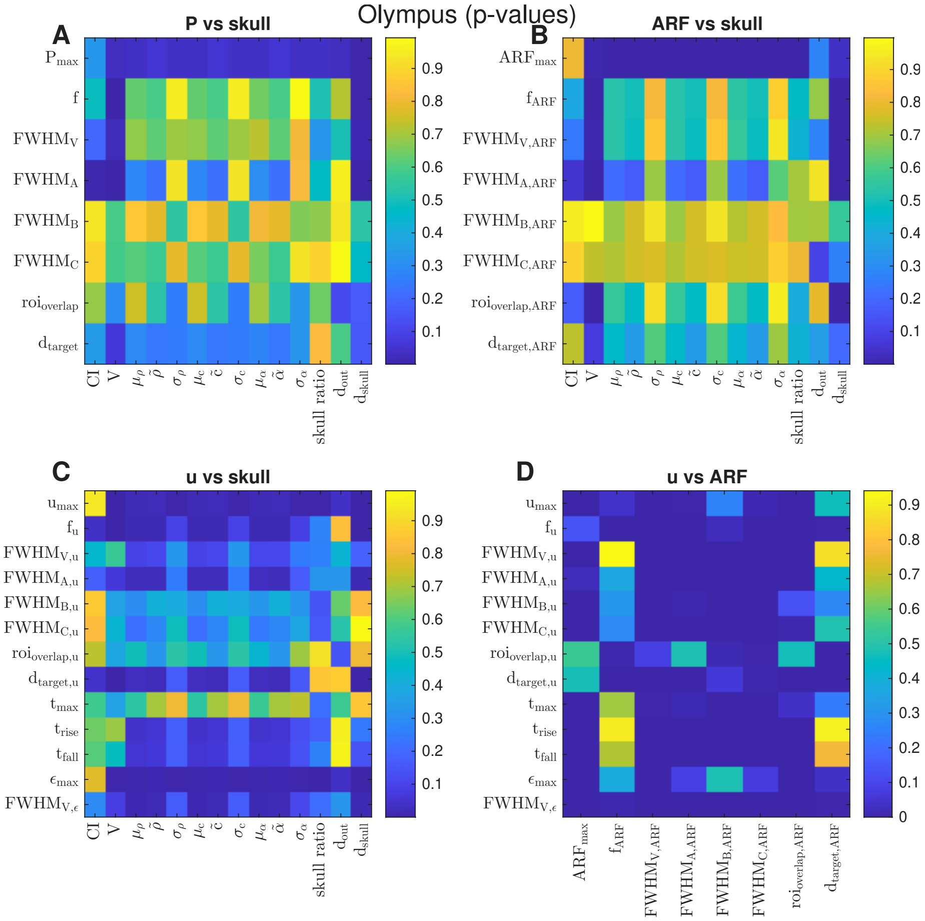



Figure 4: p-values of the Spearman's correlation for the Olympus transducer of **A**: pressure metrics versus skull metrics, **B**: ARF metrics versus skull metrics, **C**: displacement metrics versus skull metrics, and **D**: displacement metrics versus ARF metrics.

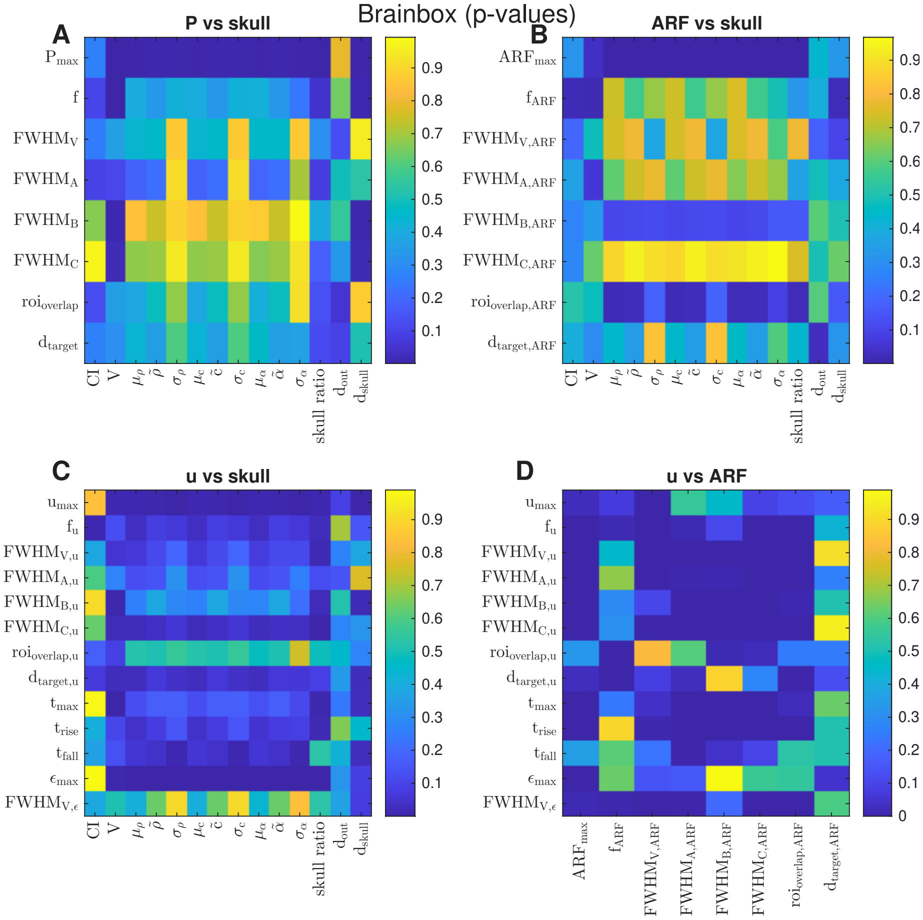


Figure 5: p-values of the Spearman's correlation for the Brainbox transducer of **A**: pressure metrics versus skull metrics, **B**: ARF metrics versus skull metrics, **C**: displacement metrics versus skull metrics, and **D**: displacement metrics versus ARF metrics.
